# Outcomes of 32,794 Peripherally Inserted Central Catheters (PICCs) in a Latin American Quaternary Hospital: A 13-Year Single-Center Cohort on Catheter-Related Deep Vein Thrombosis

**DOI:** 10.64898/2026.11.30.26368845

**Authors:** Estevão Araújo Epifânio, Carolina Carvalho Jansen Sorbello, Caroline de Aguiar dos Santos, Claudia Candido da Luz, Simone Brandi, João Carlos de Campos Guerra, Maria Fernanda Mamede Oliveira Pinto, Igor Henrique Silva Soares, Nelson Wolosker

## Abstract

**Background:** Peripherally inserted central catheters (PICCs) are widely used for medium- and long-term intravenous therapy, but catheter-related deep vein thrombosis (DVT) remains a relevant complication. Most published PICC series are small single-center cohorts or multicenter studies. Objective: To describe recorded symptomatic PICC-related DVT and associated factors in a large single-center registry. Methods: Retrospective cohort of 32,794 PICC-related registry records from January 2012 to December 2024 at a hospital in São Paulo, Brazil. A dedicated nurse-led infusion therapy team inserted the PICCs under ultrasound guidance. The outcome was symptomatic DVT confirmed by targeted Doppler ultrasonography. Variables were described using available denominators. Four exploratory comparisons were assessed with unadjusted odds ratios (ORs).Results: Median age was 73 years (IQR, 52–85), and 67.0% of records were from patients older than 60 years. The medical diagnostic group accounted for 74.6% of records. Insertion succeeded in 98.8% of records, with a single venipuncture in 91.4%, and the basilic vein was used in 88.8%. Symptomatic DVT was recorded in 453 records (1.38%), and annual proportions ranged from 0.42% to 2.26%. Median dwell time was 11 days. Unadjusted, DVT was associated with previous venous thromboembolism (2.63% vs 1.13%; OR, 2.37; 95% CI, 1.32–4.27), malignancy (1.82% vs 1.16%; OR, 1.58; 95% CI, 1.05–2.37), subclavian versus superior vena cava tip position (3.61% vs 1.36%; OR, 2.71; 95% CI, 1.19–6.18). Prophylaxis was documented in 97.8% of records and was not associated with DVT (1.24% vs 1.61%; OR, 0.77; 95% CI, 0.38–1.56). Conclusions: In the largest single-center PICC cohort reported to date, a specialized nurse-led team achieved high insertion success. The proportion of symptomatic DVT was lower than pooled international estimates. Previous venous thromboembolism, malignancy and non-central tip position were associated with DVT, which supports confirming a central tip position and monitoring high-risk patients closely. Prospective studies with systematic imaging and adjusted analyses are needed.

## INTRODUCTION

Peripherally inserted central catheters (PICCs) are a common component of modern vascular access, widely utilized throughout inpatient and outpatient settings, particularly in oncology. PICCs are widely used to deliver intravenous fluids and medications, especially in critical care units. (1) They have become a viable alternative to conventional central venous catheters (CVCs) for the administration of irritant intravenous medications or total parenteral nutrition (TPN), as well as for prolonged vascular access or frequent blood sampling. (2)

The PICC offers several advantages over other central venous catheters (3), such as reduced patient exposure and discomfort, increased comfort during treatment, and a lower risk of infection or catheter fracture. However, despite these advantages, the catheter is associated with complications (4,5), which occur infrequently. The most common issues include infections (6,7), catheter malfunction, and catheter-related thrombosis (PICC-RVT) (8).

PICC-related venous thrombosis (PICC-RVT) may range from asymptomatic thrombosis detected only by imaging to symptomatic upper-extremity deep vein thrombosis and, in severe cases, pulmonary embolism. (2)Early identification of patients at increased risk is therefore essential to enable timely diagnosis, appropriate management, and implementation of preventive strategies to reduce catheter-related complications. (6)

The incidence of thrombosis among asymptomatic individuals is substantial and is influenced by multiple patient- and catheter-related factors. A 2021 meta-analysis including 1,592 peripherally inserted central catheters reported a pooled incidence of asymptomatic PICC-related thrombosis of 22% (95% CI, 17%–29%) in adults and 19% (95% CI, 13%–26%) among patients with cancer (9). Risk factors for PICC-related venous thrombosis include patient characteristics such as tumor burden, cancer treatment, previous catheter-related thrombosis, underlying clinical conditions, and thrombophilia, as well as catheter-related factors, including catheter type, dwell time, insertion site, and the number of lumens. (10)

Most published studies on PICC-related outcomes are based on relatively small cohorts, particularly those from single centers. While larger case series have been reported, they are predominantly derived from multicenter cohorts. This study addresses this gap by reporting the largest single-center series of PICCs from Latin America and, to our knowledge, the largest single-center cohort worldwide. Its sample size is comparable to that of the largest multicenter studies currently available in the literature, providing robust real-world evidence on PICC outcomes in routine clinical practice.

This study aimed to analyze outcomes associated with 32,794 PICC-related records between 2012 and 2024 in patients admitted to a quaternary hospital with a dedicated specialized nursing team. It analyzed the number of catheters implanted over the years, the epidemiological profile of deep vein thrombosis associated with PICC, risk factors and correlations with diagnoses during catheter implantation, and the recorded use of deep vein thrombosis prophylaxis.

## METHODS

### Design

This retrospective cohort study employed a quantitative, non-experimental approach to classify and statistically analyze past events from January 2012 to December 2024. The study was approved by the Medical Ethics Committee under CAAE number 65125022.6.0000.0071. The procedural form did not contain direct patient-identifying information.

### Study site and data collection

The study was conducted at a tertiary hospital in the southern region of São Paulo, Brazil, recognized for its specialized healthcare services.

The Infusion Therapy Team (ITT) inserts and monitors peripherally inserted central catheters (PICCs) and peripheral catheters in patients with difficult venous access, as well as central venous catheters (CVCs) placed by medical staff.

The ITT carries out various activities, including patient assessment, catheter insertion, and ongoing device monitoring. For each procedure, a data form was completed to record patient information, catheter characteristics, insertion details, any complications encountered, and catheter removal. Importantly, the form does not include any patient-identifying information.

After completion, the data were entered into a Microsoft Excel database, and two ITT monitors managed and maintained it.

### Population/sample

The study comprised 32,794 PICC-related records. The source population included consultations for PICC assessment, including assessments in which insertion did not occur. Insertion status was available for 31,622 records: 31,229 documented successful insertion and 393 documented failures.

Accordingly, this descriptive report used the registry record as the unit, not a confirmed unique patient or a successfully implanted catheter. We applied no age restriction to the registry description.

The available tabulations did not report the number of unique patients or the frequency of repeated PICC episodes in the same patient. We retained the 32,794-record denominator to describe the study and treated the denominator discrepancy as a limitation when interpreting DVT frequency. Variable-specific denominators were used throughout.

### Procedures

Nurses specializing in infusion therapy inserted PICCs in inpatient and outpatient settings, including general wards, intensive care units, and procedural areas. Recorded devices included PowerPICC, BioFlo, valved Groshong catheters, and other devices. Insertion involved ultrasound-guided venipuncture, aseptic technique, and local anesthesia. We estimated catheter length before advancement and assessed flow, blood return, and radiographic tip position before use.

We analyzed tip location using the anatomical categories recorded in the registry. We did not consider a superior vena cava (SVC) category equivalent to a precisely documented cavoatrial junction position. The tabulations did not include the timing of radiography, repositioning, or final device use.

The infusion therapy team performed dressing changes and insertion-site assessments during hospitalization. Patients and relatives received instructions about catheter care and warning symptoms, including swelling, pain, limb discoloration, and fever. The team removed catheters at treatment completion or earlier when clinically indicated.

### Outcome ascertainment and follow-up

The outcome of interest was symptomatic DVT recorded in association with a PICC. The clinical workflow used targeted Doppler ultrasonography when DVT was suspected; systematic ultrasound screening of asymptomatic patients was not reported. Records without a documented DVT event were therefore not assumed to have a negative screening examination.

Routine monitoring was intended to continue until catheter removal or death. Some patients were discharged with a PICC in place. The completeness of post-discharge event ascertainment, the last date of follow-up, and the treatment of catheters still in place at the end of the study period were not established. We therefore report the proportion of registry records with recorded DVT, without estimating a catheter-day incidence rate or cumulative incidence over a defined follow-up horizon.

### Covariates and missing data

Variables included demographics, care setting, grouped clinical diagnoses, comorbidities, catheter characteristics, insertion details, recorded VTE risk category, prophylaxis, dwell time, and reasons for removal. Malignancy was analyzed as the recorded condition, without assuming that it represented active cancer. Prophylaxis categories were none, non-pharmacological, pharmacological, and combined. They did not establish the treatment indication, start date, dose, duration, adherence, or whether medication represented prophylactic or therapeutic anticoagulation.

Analyses used available observations for each variable; missing values were not imputed. Data availability was calculated relative to all 32,794 records to show the extent of documentation. These percentages do not distinguish true missingness from periods before a variable was introduced, structural inapplicability, or other reasons for non-recording. Adult BMI availability, for example, is shown relative to the full registry rather than an established denominator of eligible adults.

### Statistical analysis

We present categorical variables as counts and percentages based on non-missing observations, and continuous variables as medians and interquartile ranges. Annual DVT proportions use each year’s registry records as the denominator.

After reviewing the tabulated data, we selected four exploratory comparisons not part of a prespecified predictive model: previous VTE versus none, malignancy versus none, subclavian versus SVC tip location, and recorded prophylaxis versus none. We calculated unadjusted odds ratios from 2×2 tables, with 95% confidence intervals and two-sided P values based on the normal approximation to the log odds ratio. We obtained counts without recorded DVT by subtracting DVT counts from corresponding totals.

No adjusted estimates are reported; intervals and P values were not corrected for multiple comparisons or within-patient clustering of repeated catheters. Sparse events may compromise the approximation’s accuracy. We did not calculate catheter-day rates or time-to-event estimates because validated exposure times and event dates were unavailable. All associations were considered hypothesis-generating.

## RESULTS

The cohort contained 32,794 PICC-related records from 2012 to 2024, including 453 with recorded symptomatic DVT (1.38%). Annual volume increased from 1,407 records in 2012 to 3,997 in 2024, with fluctuations; Figure 1 also shows annual recorded symptomatic DVT proportions. Insertion status was documented in 31,622 records, comprising 31,229 successful insertions and 393 failures; status was unavailable for 1,172 records.

**Figure 1.**
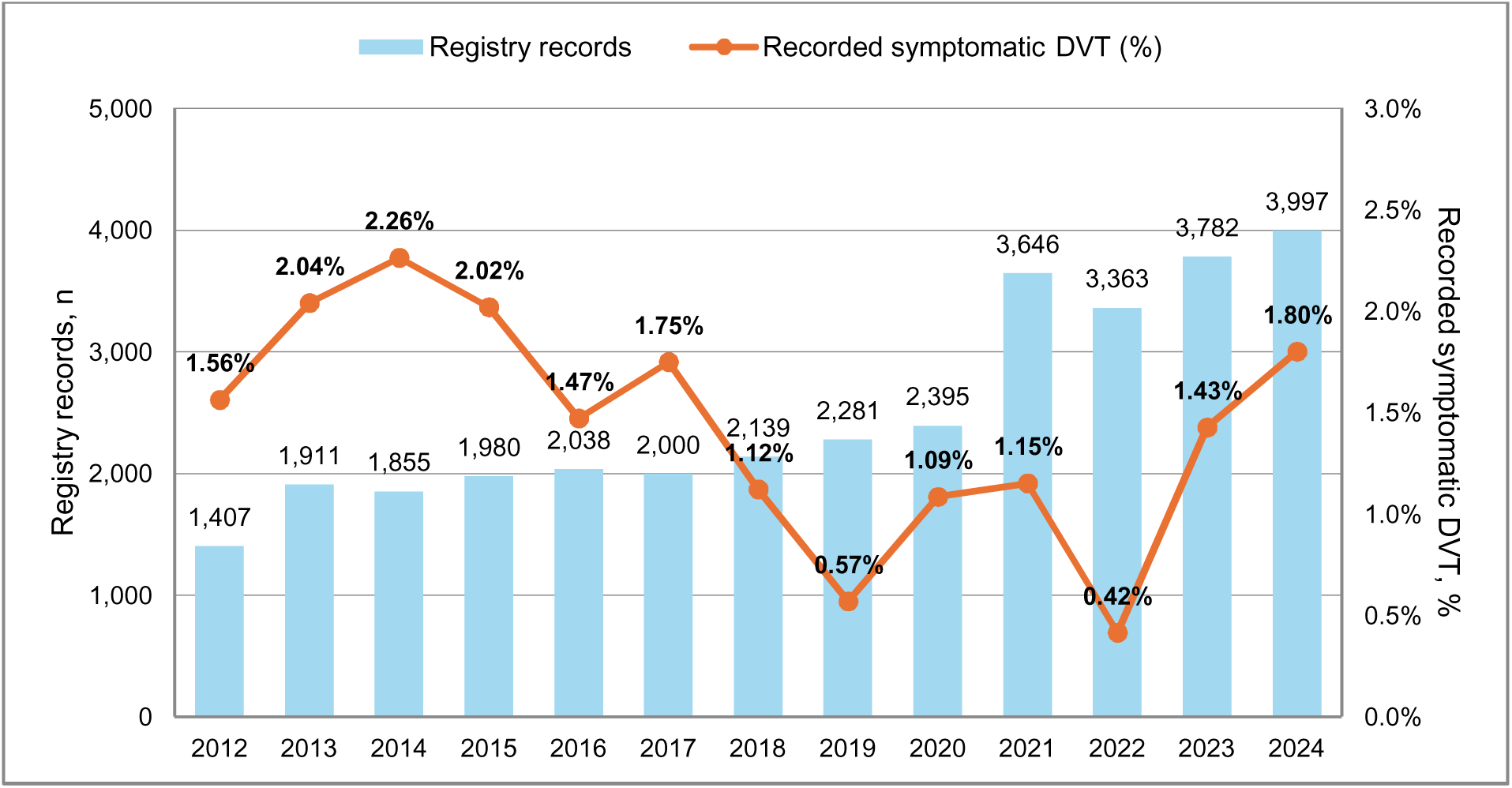
Annual number of PICC-related registry records and proportion of recorded symptomatic DVT, 2012–2024. Bars represent annual registry records (left axis); the line represents recorded symptomatic DVT as a percentage of that year’s records (right axis). Records include assessments without documented successful insertion and do not count confirmed unique patients. Percentages are recorded event proportions, not catheter-day incidence rates.

Unless otherwise specified, subgroup DVT proportions below use the number of records in each category as the denominator, rather than the total number of DVT records. They therefore differ from the column-specific distributions shown in Tables 1–3 and 6.

**Table 1.**
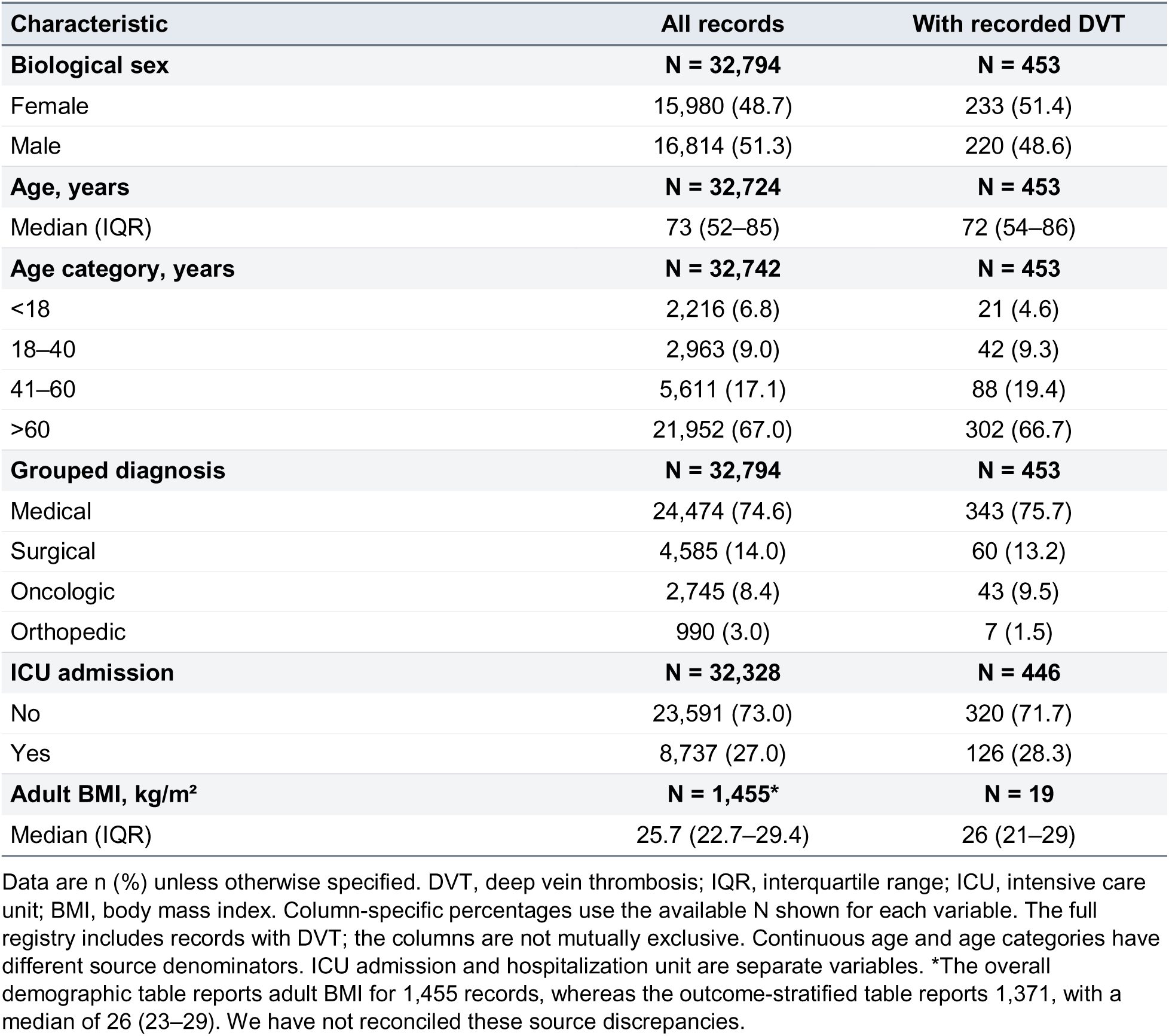
Demographic characteristics and clinical profile.

**Table 2.** Selected recorded comorbidities.

| **Comorbidity** | **All records<br>n/N (%)** | **With recorded DVT<br>n/N (%)** |
|---|---|---|
| Any comorbidity | 16,197/21,958 (73.8) | 193/254 (76.0) |
| Arterial hypertension | 9,248/21,958 (42.1) | 108/254 (42.5) |
| Diabetes | 5,255/21,958 (23.9) | 68/254 (26.8) |
| Dyslipidemia | 4,001/21,958 (18.2) | 52/254 (20.5) |
| Previous stroke | 1,062/21,958 (4.8) | 12/254 (4.7) |
| Renal disease | 964/21,958 (4.4) | 10/254 (3.9) |
| Obesity | 920/21,930 (4.2) | 12/253 (4.7) |
| Previous VTE | 456/21,958 (2.1) | 12/254 (4.7) |
| Smoking | 73/21,958 (0.3) | 2/254 (0.8) |
| COVID-19 | 1,671/16,813 (9.9) | 25/203 (12.3) |
| Malignancy | 1,651/11,142 (14.8) | 30/140 (21.4) |

Percentages describe comorbidity prevalence within each column using the corresponding available denominator, not the probability of DVT. Comorbidities may coexist. The full-registry column includes records with DVT. VTE, venous thromboembolism. Malignancy activity, stage, and treatment were not specified.

**Table 3.** Catheter and insertion characteristics.

| **Characteristic** | **All records** | **With recorded DVT** |
|---|---|---|
| **Catheter size, Fr** | **N = 28,759** | **N = 392** |
| Median (IQR) | 5 (5–5) | 5 (5–5) |
| **Number of lumens** | **N = 28,805** | **N = 392** |
| Single | 2,042 (7.1) | 20 (5.1) |
| Double | 24,598 (85.4) | 343 (87.5) |
| Triple | 2,165 (7.5) | 29 (7.4) |
| **Venipuncture attempts** | **N = 31,824** | **N = 451** |
| Median (IQR) | 1 (1–1) | 1 (1–1) |
| **Insertion success** | **N = 31,622** | **N = 453** |
| No | 393 (1.2) | 0 (0.0) |
| Yes | 31,229 (98.8) | 453 (100.0) |
| **Punctured vessel** | **N = 30,024** | **N = 409** |
| Basilic | 26,663 (88.8) | 369 (90.2) |
| Brachial | 2,793 (9.3) | 35 (8.6) |
| Cephalic | 550 (1.8) | 5 (1.2) |
| Median cubital | 15 (0.05) | 0 (0.0) |
| Saphenous | 1 (<0.01) | 0 (0.0) |
| Axillary | 2 (0.01) | 0 (0.0) |
| **Laterality** | **N = 21,761** | **N = 254** |
| Right | 16,478 (75.7) | 180 (70.9) |
| Left | 5,283 (24.3) | 74 (29.1) |
| **Catheter tip location on X-ray** | **N = 28,401** | **N = 391** |
| Superior vena cava (SVC) | 24,953 (87.9) | 340 (87.0) |
| Atrium | 3,148 (11.1) | 41 (10.5) |
| Subclavian | 166 (0.6) | 6 (1.5) |
| Brachiocephalic | 118 (0.4) | 4 (1.0) |
| Axillary | 8 (0.03) | 0 (0.0) |
| Other | 8 (0.03) | 0 (0.0) |
| **Internal catheter length, cm** | **N = 21,315** | **N = 253** |
| Median (IQR) | 36 (34–39) | 37 (34–40) |
| **Catheter-to-vein ratio, %** | **N = 460** | **N = 2** |
| Median (IQR) | 15 (15–25) | 15 (15–15) |

Data are n (%) unless otherwise specified; column-specific denominators are shown by variable. Fr, French; IQR, interquartile range. A single puncture does not establish successful placement on the first attempt. Tip categories do not distinguish initial from final position after repositioning; SVC does not establish a confirmed cavoatrial-junction position. Catheter-to-vein ratio was available for only two DVT records.

### Demographic and clinical characteristics

The median recorded age was 73 years (IQR, 52–85) overall and 72 years (IQR, 54–86) among records with DVT (Table 1). Individuals older than 60 years accounted for 67.0% of records with age-category information and 302 of the 453 DVT records (66.7%). Female patients accounted for 233 DVT records (51.4%); DVT proportions were 1.46% in female records (233/15,980) and 1.31% in male records (220/16,814). By age category, DVT was recorded in 0.95% of records for individuals younger than 18 years (21/2,216), 1.42% at 18–40 years (42/2,963), 1.57% at 41–60 years (88/5,611), and 1.38% above 60 years (302/21,952).

The medical diagnostic group predominated in the registry (74.6%) and accounted for 343 DVT records (75.7%). Category-specific DVT proportions were 1.40% in the medical group (343/24,474), 1.31% in the surgical group (60/4,585), 1.57% in the oncologic group (43/2,745), and 0.71% in the orthopedic group (7/990). Of 32,323 records with a documented hospitalization unit, 32.4% were from general wards, 26.5% from semi-intensive care, and 26.2% from intensive care.

ICU-admission information was available for 446 DVT records, of which 126 (28.3%) documented ICU admission. DVT proportions were 1.44% with ICU admission (126/8,737) and 1.36% without ICU admission (320/23,591). Adult BMI was available for only 19 DVT records, with a median of 26 kg/m² (IQR, 21–29); Table 1 details the inconsistent overall BMI denominators.

Comorbidities were recorded in 16,197 of 21,958 records with this information (73.8%) (Table 2). Among the 254 DVT records with corresponding comorbidity data, 193 (76.0%) had at least one comorbidity, including hypertension in 108 (42.5%), diabetes in 68 (26.8%), and dyslipidemia in 52 (20.5%). DVT was recorded in 1.17% of records with hypertension (108/9,248), 1.29% with diabetes (68/5,255), and 1.30% with dyslipidemia (52/4,001).

Previous VTE was documented in 456 records, including 12 with DVT. The DVT proportion was 2.63% with previous VTE (12/456), compared with 1.13% without previous VTE (242/21,502). Similarly, DVT was recorded in 1.82% of records with malignancy (30/1,651), compared with 1.16% without malignancy (110/9,491). Among records with COVID-19 information, DVT proportions were 1.50% with COVID-19 (25/1,671) and 1.18% without COVID-19 (178/15,142). These descriptions use variable-specific available denominators; comorbidities could coexist.

### Catheter and insertion characteristics

PowerPICC devices accounted for 15,247 of 18,179 records with catheter-type information (83.9%); DVT-stratified data by device type were unavailable. The median catheter size was 5 Fr (IQR, 5–5) both overall and among the 392 DVT records with size information (Table 3). Double-lumen devices predominated overall (85.4%) and accounted for 343 of 392 DVT records with lumen information (87.5%). DVT proportions were 0.98% for single-lumen devices (20/2,042), 1.39% for double-lumen devices (343/24,598), and 1.34% for triple-lumen devices (29/2,165).

A single venipuncture was documented in 29,083 of 31,824 records (91.4%); the median number of punctures was one (IQR, 1–1) both overall and among the 451 DVT records with this information. All 453 DVT records documented successful insertion. Among 409 DVT records with punctured-vessel information, 369 (90.2%) involved the basilic vein, 35 (8.6%) the brachial vein, and five (1.2%) the cephalic vein. Corresponding DVT proportions were 1.38% (369/26,663), 1.25% (35/2,793), and 0.91% (5/550). With laterality recorded, DVT proportions were 1.09% on the right (180/16,478) and 1.40% on the left (74/5,283).

Tip location was documented in 391 DVT records: 340 (87.0%) were categorized as SVC, 41 (10.5%) as atrial, six (1.5%) as subclavian, and four (1.0%) as brachiocephalic.

Although most DVT events occurred in the predominant SVC category, the category-specific proportions were 1.36% for SVC (340/24,953), 1.30% for atrial (41/3,148), 3.61% for subclavian (6/166), and 3.39% for brachiocephalic tip locations (4/118). The latter two proportions were based on few events.

The median internal catheter length was 36 cm (IQR, 34–39) overall and 37 cm (IQR, 34–40) among the 253 DVT records with this measurement. Catheter-to-vein ratio was documented in only 460 records, including two with DVT. Its median was 15% (IQR, 15–25) overall, and both DVT records had a value of 15%; these sparse data did not permit assessment of its relationship with DVT.

### Follow-up and catheter removal

Recorded indications included administration of vesicant drugs or drugs with extreme pH, antibiotic therapy, and difficult peripheral venous access. Among 23,505 records with discharge-status information, 4,941 (21.0%) documented discharge with the PICC in place. Home care was the most frequently recorded destination (1,815/2,846, 63.8%). DVT counts stratified by discharge status or destination were unavailable in the tabulations.

Completion of therapy was the most common recorded reason for catheter removal (20,280/24,730, 82.0%), followed by death (2,594/24,730, 10.5%) and infection (818/24,730, 3.3%) (Table 4). DVT or thrombosis was the recorded removal reason in 324 records (1.31% of records with a removal reason). This count is distinct from the 453 recorded DVT events; the tabulations did not establish the proportion of DVT events followed by catheter removal.

**Table 4.** Follow-up and recorded reasons for catheter removal.

| **Characteristic** | **Recorded value** |
|---|---|
| **Discharge with PICC in place** | **N = 23,505** |
| No | 18,564 (79.0) |
| Yes | 4,941 (21.0) |
| **Recorded reason for removal** | **N = 24,730** |
| Completion of therapy | 20,280 (82.0) |
| Death | 2,594 (10.5) |
| Infection | 818 (3.3) |
| DVT / thrombosis | 324 (1.3) |
| Malfunction / malposition | 241 (1.0) |
| Breakage / loss | 236 (1.0) |
| Patient condition | 22 (0.1) |
| Other | 139 (0.6) |
| Catheter exchange | 76 (0.3) |
| **Dwell time: all available records** | **N = 24,853** |
| Median (IQR), days | 11 (6–20) |
| Range, days | 0–1,098 |
| **Dwell time: records with DVT** | **N = 426** |
| Median (IQR), days | 11 (7–21) |
| Range, days | 0–398 |

Data are n (%) unless otherwise specified. Percentages use the available denominator shown for each variable. Death is a reason for catheter removal, not a patient-level mortality estimate. DVT as a removal reason is not equivalent to all recorded DVT events. Dwell time is not necessarily the interval from insertion to DVT; we retained the reported extreme values without unverified correction.

Dwell time was available for 426 of the 453 DVT records (94.0%), with a median of 11 days (IQR, 7–21), compared with 11 days (IQR, 6–20) among all 24,853 records with dwell-time data. These measurements describe catheter duration, not the interval from insertion to thrombosis, and therefore do not establish when DVT developed.

### Recorded PICC-related DVT

Across the full study, symptomatic DVT was recorded in 453 of 32,794 records (1.38%) (Figure 1 and Table 5). Annual proportions fluctuated, peaking at 2.26% in 2014 (42/1,855) and reaching a low of 0.42% in 2022 (14/3,363). The proportion subsequently increased to 1.43% in 2023 (54/3,782) and 1.80% in 2024 (72/3,997). Thus, 2024 had the largest absolute number of recorded DVT events, but not the highest annual proportion. These values use annual registry records as the denominator rather than confirmed successful insertions or catheter-days.

**Table 5.** Annual recorded symptomatic DVT.

| **Year** | **Registry records, n** | **Recorded DVT, n** | **Recorded DVT, %** |
|---|---|---|---|
| 2012 | 1,407 | 22 | 1.56 |
| 2013 | 1,911 | 39 | 2.04 |
| 2014 | 1,855 | 42 | 2.26 |
| 2015 | 1,980 | 40 | 2.02 |
| 2016 | 2,038 | 30 | 1.47 |
| 2017 | 2,000 | 35 | 1.75 |
| 2018 | 2,139 | 24 | 1.12 |
| 2019 | 2,281 | 13 | 0.57 |
| 2020 | 2,395 | 26 | 1.09 |
| 2021 | 3,646 | 42 | 1.15 |
| 2022 | 3,363 | 14 | 0.42 |
| 2023 | 3,782 | 54 | 1.43 |
| 2024 | 3,997 | 72 | 1.80 |
| Total | 32,794 | 453 | 1.38 |

DVT, deep vein thrombosis. Annual percentages use all registry records for the corresponding year, not a reconciled number of successful catheter insertions. These are recorded event proportions, not catheter-day incidence rates.

**Table 6.**
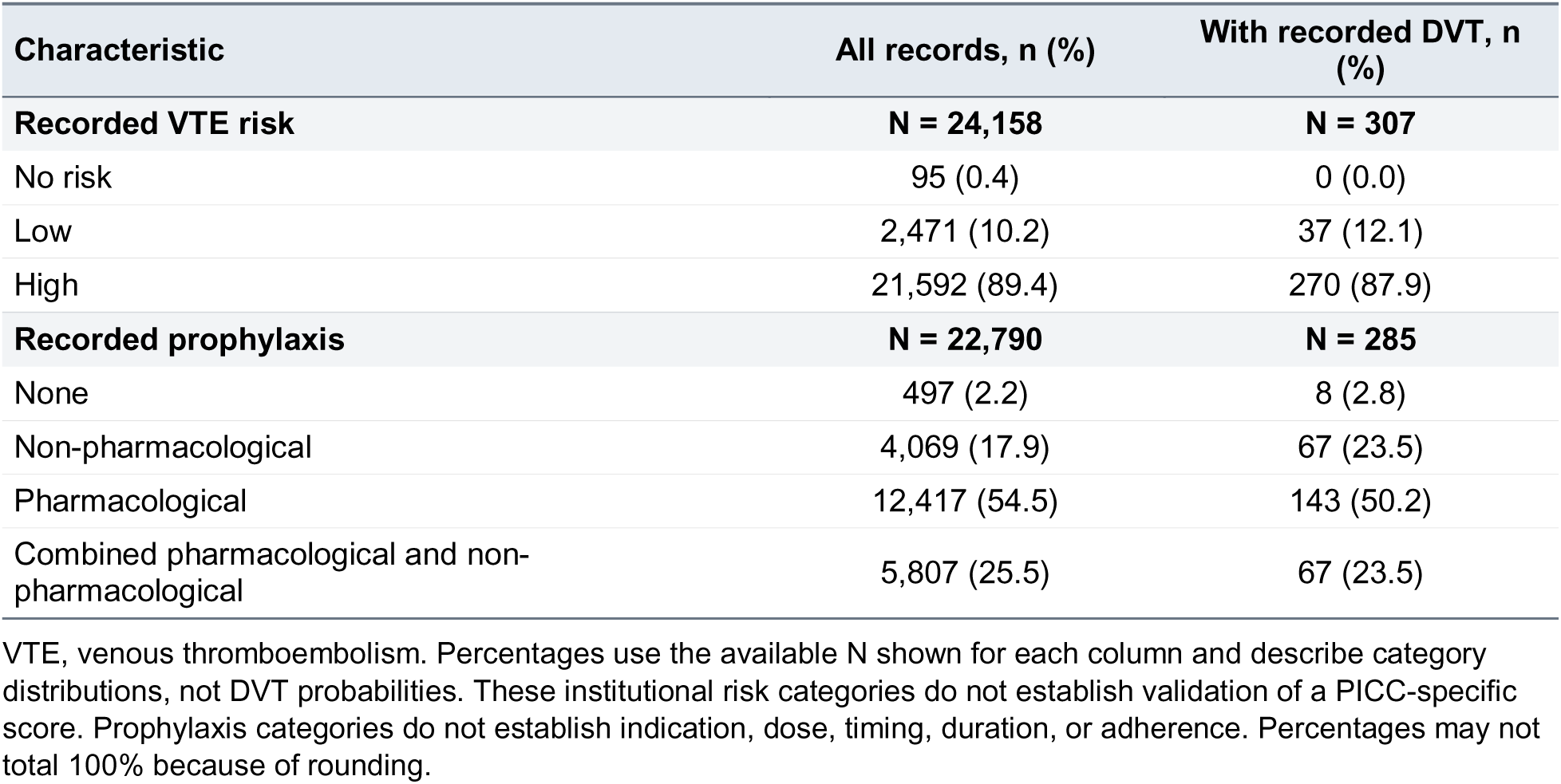
Recorded VTE risk categories and prophylaxis.

VTE risk category was documented in 24,158 records, including 307 with DVT (Table 6). High-risk records represented 89.4% of those classified and accounted for 270 DVT events (87.9% of DVT records with a risk category). The remaining 37 events occurred in the low-risk category. Category-specific DVT proportions were 1.25% in high-risk records (270/21,592), 1.50% in low-risk records (37/2,471), and 0% in records with no risk category (0/95). These are descriptive results for the recorded institutional categories, not a validation of their predictive performance.

Prophylaxis information was available for 22,790 records, including 285 with DVT; 22,293 records (97.8%) documented some form of prophylaxis. Among DVT records with prophylaxis information, 143 (50.2%) were in the pharmacological-only category, 67 (23.5%) in the non-pharmacological-only category, 67 (23.5%) in the combined category, and eight (2.8%) in the no-prophylaxis category. Corresponding category-specific DVT proportions were 1.15% (143/12,417), 1.65% (67/4,069), 1.15% (67/5,807), and 1.61% (8/497), respectively. Overall, DVT was recorded in 1.24% of records with any prophylaxis (277/22,293). These descriptive comparisons do not establish prophylactic effectiveness.

### Exploratory unadjusted associations

The four exploratory categorical comparisons are summarized in Table 7. The higher recorded DVT proportions with previous VTE (2.63% versus 1.13%) and malignancy (1.82% versus 1.16%) corresponded to unadjusted ORs of 2.37 (95% CI, 1.32–4.27; P = 0.0039) and

**Table 7.** Exploratory unadjusted associations with recorded DVT.

| **Comparison** | **First category<br>DVT, n/N (%)** | **Reference category<br>DVT, n/N (%)** | **OR (95% CI)** | **P value** |
|---|---|---|---|---|
| Previous VTE vs none | 12/456<br>(2.63%) | 242/21,502<br>(1.13%) | 2.37<br>(1.32–4.27) | 0.0039 |
| Malignancy vs none | 30/1,651<br>(1.82%) | 110/9,491<br>(1.16%) | 1.58<br>(1.05–2.37) | 0.0280 |
| Subclavian vs SVC tip | 6/166<br>(3.61%) | 340/24,953<br>(1.36%) | 2.71<br>(1.19–6.18) | 0.0173 |
| Any prophylaxis vs none | 277/22,293<br>(1.24%) | 8/497<br>(1.61%) | 0.77<br>(0.38–1.56) | 0.4676 |

The first category is compared with the second, reference category named in each row. N is the number of records in that exposure category with the necessary information. We obtained counts without recorded DVT by subtracting DVT counts from the corresponding totals. We calculated ORs, 95% confidence intervals, and two-sided P values from the 2×2 counts using the normal approximation to the log OR. We made no adjustment for covariates, multiple comparisons, or repeated catheters within patients. Sparse event counts limit precision; the prophylaxis comparison does not establish effectiveness. OR, odds ratio; CI, confidence interval.

1.58 (95% CI, 1.05–2.37; P = 0.0280), respectively. Subclavian versus SVC tip location was also associated with recorded DVT (3.61% versus 1.36%; OR, 2.71; 95% CI, 1.19–6.18; P = 0.0173), although only six events occurred in the subclavian category.

For any recorded prophylaxis versus none, DVT proportions were 1.24% and 1.61%, respectively; the unadjusted OR was 0.77 (95% CI, 0.38–1.56; P = 0.4676). The confidence interval included unity. All four comparisons were unadjusted and hypothesis-generating, without correction for multiple comparisons or repeated catheters within patients; this reanalysis did not provide adjusted or time-to-event estimates.

## DISCUSSION

In this 13-year registry of 32,794 PICC-related records, symptomatic DVT was recorded in 1.38% of records. To our knowledge, this is the largest single-center PICC series reported from Latin America and worldwide. Annual registry volume nearly tripled over the study period, from 1,407 records in 2012 to 3,997 in 2024, reflecting the growing reliance on PICCs for hospitalized patients who require medium- and long-term intravenous therapy. Notably, volume increased markedly in 2021, despite the substantial nationwide reduction in vascular procedures documented across the Brazilian public health system during the COVID-19 pandemic (18). This suggests that PICC placement was sustained as an essential, non-deferrable component of care for hospitalized patients requiring reliable intravenous access.

The recorded proportion of symptomatic DVT compares favorably with the literature. A recent systematic review reported pooled PICC-related thrombosis rates of 4.86% overall and as high as 9% in patients with hematologic malignancies (11), and a meta-analysis showed that PICCs carry a higher risk of venous thromboembolism than centrally inserted catheters (13). These figures are also higher than the complication rates generally reported for totally implantable ports, whose implantation technique, historical development, and complication spectrum have been well characterized in the vascular surgery literature (3,12,19,20). The most comparable regional benchmark is a Brazilian retrospective cohort of 11,588 PICCs placed in oncologic and critically ill patients, which reported a DVT prevalence of 1.8% (17). That rate is similar in magnitude to ours despite differences in case mix and follow-up, and both series relied on ultrasound-guided insertion by dedicated vascular access teams. Nevertheless, our figure reflects only symptomatic, clinically recorded events and should not be directly equated with pooled estimates that include asymptomatic thrombosis detected by systematic imaging (9).

The study population was predominantly elderly (67.0% older than 60 years; median age, 73 years) and composed mainly of patients in the medical diagnostic group (74.6%), with approximately one quarter of records documenting ICU admission. Together with indications such as vesicant drugs and prolonged antibiotic therapy, this profile reflects the clinical complexity of patients treated at a quaternary center. Despite this complexity, DVT proportions were remarkably homogeneous across sex, age categories, diagnostic groups, and ICU admission, ranging from approximately 1.3% to 1.6% in most strata. Lower proportions were observed in records of patients younger than 18 years (0.95%) and in the orthopedic group (0.71%), although the latter was based on only seven events. The similar proportions in records with and without ICU admission (1.44% vs 1.36%) contrast with the higher rates of PICC-related thrombosis reported in critically ill patients (21) and may reflect the standardized insertion and maintenance practices applied across all care settings.

Among patient-related factors, a previous history of VTE was associated with a higher recorded DVT proportion (2.63% vs 1.13%; unadjusted OR, 2.37; 95% CI, 1.32–4.27), as was recorded malignancy (1.82% vs 1.16%; OR, 1.58; 95% CI, 1.05–2.37). These findings are consistent with an individual patient-data meta-analysis in cancer patients and with the Michigan Risk Score, both of which identified previous thrombosis and cancer as predictors of catheter-related thrombosis (10,14). The Brazilian cohort of 11,588 PICCs likewise identified previous DVT as an independent risk factor (17). However, our estimates are unadjusted, malignancy activity and treatment were not recorded, and comorbidity information was unavailable for a substantial proportion of records; these associations should therefore be considered hypothesis-generating. Records with COVID-19 showed a slightly higher DVT proportion than those without (1.50% vs 1.18%), a difference that was not formally tested. The most frequent comorbidities (hypertension, diabetes, and dyslipidemia) showed DVT proportions close to that of records with available comorbidity data, suggesting no meaningful association in this cohort.

Device selection was highly standardized: PowerPICC devices accounted for 83.9% of records with this information, and the median catheter size was 5 Fr both overall and among DVT records. This homogeneity limited our ability to evaluate catheter caliber, which has been associated with thrombotic risk mainly through its effect on the catheter-to-vein ratio (16). Single-lumen devices showed a lower DVT proportion (0.98%) than double-lumen (1.39%) and triple-lumen devices (1.34%), although these differences were not formally tested. The direction of this finding is consistent with the Michigan Risk Score (MRS), a validated tool derived from a large North American registry, in which multi-lumen PICCs were one of five independent predictors of catheter-related thrombosis, alongside previous DVT, active cancer, a concurrent central line, and an elevated white blood cell count (14). A recent multicenter external validation of the MRS across 16 Brazilian hospitals found that, among its five components, only VTE history and lumen number remained significantly associated with DVT, with lower discriminative performance than in the original derivation cohort (15). Taken together, these data support selecting the smallest number of lumens adequate for the prescribed therapy.

Insertion performance was high: a single venipuncture was documented in 91.4% of records and insertion success in 98.8%. Although a single puncture does not necessarily equate to successful placement on the first attempt, these figures highlight the practical value of maintaining a nursing team dedicated to infusion therapy and are consistent with the low complication rates reported in other nurse-led PICC programs (22). Ultrasound-guided puncture of the basilic vein was the predominant approach (88.8%). DVT proportions were similar for basilic (1.38%) and brachial (1.25%) access and lowest for the cephalic vein (0.91%), although the latter was based on only five events. Left-sided insertions showed a higher DVT proportion than right-sided insertions (1.40% vs 1.09%). Although the longer and more angulated course of left-sided catheters through the brachiocephalic vein has been proposed as a mechanism for thrombosis, previous studies found no significant association between insertion side and catheter-related thrombosis (23,24). Moreover, laterality was recorded in only two thirds of our records, and this difference was not formally tested.

Catheter tip position showed the strongest unadjusted association among technical factors. Tips categorized as subclavian were associated with a higher DVT proportion than those in the SVC (3.61% vs 1.36%; OR, 2.71; 95% CI, 1.19–6.18), and a similar proportion was observed for brachiocephalic tips (3.39%). This finding aligns with current literature, which classifies inadequate tip positioning as an aggravating factor for thrombotic risk; in a prospective Doppler study, misplaced catheter tips were associated with a markedly higher rate of catheter-related DVT than tips in the SVC or at the cavoatrial junction (24). A central tip position favors greater hemodilution during infusion of vasculotoxic agents and reduces direct contact between the catheter tip and the venous wall, thereby limiting mechanical trauma to the intima. These results should nevertheless be interpreted with caution: they were based on only six and four events, respectively, the registry did not distinguish initial from final tip position after repositioning, and the SVC category did not confirm placement at the cavoatrial junction.

The median internal catheter length was similar in records with and without DVT (37 vs 36 cm). The catheter-to-vein ratio (CVR) deserves specific comment. International guidelines, including those of the Infusion Nurses Society, recommend keeping the CVR below 45% to reduce the risk of PICC-associated thrombosis, and cohort data have shown that a CVR above this threshold can increase the relative risk of venous thromboembolism two- to thirteen-fold (16). In our registry, however, CVR was recorded in only 460 records and in only two of the 453 DVT records, precluding any inference about its association with thrombosis. This is best interpreted as a data-completeness limitation rather than evidence against the relevance of CVR. Systematic ultrasound measurement and documentation of vein diameter at the time of puncture would allow this modifiable, procedure-level risk factor to be properly evaluated going forward.

One in five records (21.0%) documented discharge with the PICC in place, most often to home care. Because post-discharge surveillance was not systematically established, symptomatic DVT occurring after discharge may have been under-recorded, which could partly explain the low proportion observed. Removal due to thrombosis was recorded in 324 records, fewer than the 453 recorded DVT events. This suggests that some catheters may have remained in place after DVT diagnosis, in line with current guidance indicating that a functioning, well-positioned catheter that is still needed does not have to be removed when anticoagulation is started (25); however, the registry did not link DVT events to removal decisions. The median dwell time was short (11 days) and similar in records with and without DVT. Shorter device exposure than in oncology-focused cohorts, such as the Brazilian series with a median of 15.3 days (17), may also contribute to the low DVT proportion. Finally, death was the reason for removal in 10.5% of records, a competing event that precludes subsequent thrombosis detection and that could not be addressed without time-to-event data.

Annual DVT proportions fluctuated considerably, from a peak of 2.26% in 2014 to a low of 0.42% in 2022, followed by increases to 1.43% in 2023 and 1.80% in 2024. These variations should be interpreted with caution. Possible explanations include changes in case mix, particularly during and after the COVID-19 pandemic, changes in device and prophylaxis practices, and variations over time in event documentation in the registry. Because we did not perform a time-stratified analysis, these temporal patterns remain descriptive and warrant further investigation.

Prophylaxis was documented in 97.8% of records with this information. The DVT proportion was slightly lower with any recorded prophylaxis than without (1.24% vs 1.61%), but the difference was not statistically significant (OR, 0.77; 95% CI, 0.38–1.56), and only eight events occurred in the no-prophylaxis group. Because the registry did not record indication, timing, dose, or adherence, and because patients receiving prophylaxis probably had a higher baseline risk, these data cannot establish prophylactic effectiveness. This is consistent with earlier randomized controlled trials that failed to demonstrate a reduction in symptomatic catheter-related thrombosis with the routine use of warfarin or low-molecular-weight heparin (26,27,28). Nevertheless, the high adherence to institutional VTE prophylaxis protocols may have contributed to the low overall DVT proportion observed in our service.

This study has several strengths. Its sample size, to our knowledge the largest single-center PICC cohort reported worldwide, yielded 453 recorded DVT events, more than most published PICC cohorts, allowing the description of uncommon subgroups such as malpositioned tips. The 13-year time span captures the evolution of institutional practice, technology, and case complexity, and insertion and maintenance by a single, dedicated, specially trained infusion therapy team limit the inter-operator and inter-institutional variability inherent to multicenter series.

Nevertheless, several limitations warrant consideration. First, this was a retrospective analysis of a Microsoft Excel-based registry rather than a structured electronic health record, which resulted in variable denominators across tables and substantial missing data for several variables, including comorbidities, laterality, BMI, and catheter-to-vein ratio. Second, the unit of analysis was the registry record rather than the patient; the number of unique patients and of repeated catheters per patient was unavailable, and within-patient clustering was not accounted for. Third, only patients with clinical suspicion of DVT underwent targeted Doppler ultrasonography. Because asymptomatic thrombosis has been reported in up to 22% of PICC recipients when systematic imaging surveillance is performed (9), our results reflect symptomatic, clinically recorded DVT rather than the true incidence of catheter-related thrombosis.

From a clinical-practice standpoint, our findings support maintaining specialized nursing teams for PICC insertion and care; ultrasound-guided puncture, preferably of the basilic vein; confirmation of a central tip position, with correction of tips located in the subclavian or brachiocephalic veins; selection of the smallest number of lumens adequate for the prescribed therapy; and closer surveillance of patients with previous VTE or malignancy. Prospective multicenter studies with systematic imaging surveillance, standardized CVR measurement, patient-level data, and adjusted time-to-event analyses are needed to confirm these associations and to recalibrate risk-prediction tools for local populations.

## CONCLUSION

In this 13-year, single-center registry of 32,794 PICC-related records, a dedicated, ultrasound-trained infusion therapy team achieved 98.8% insertion success, with a single venipuncture in 91.4%. Symptomatic DVT was recorded in 1.38%, below pooled international estimates.

In unadjusted analyses, previous VTE, malignancy, and subclavian tip position were associated with DVT; prophylaxis was not. Thrombotic risk appears to reflect patient-related and technical factors, some of which are modifiable, such as tip position.

Our results support specialized nurse-led PICC programs to maximize procedural safety. Prospective multicenter studies with systematic imaging surveillance and adjusted analyses are needed to confirm these findings.

## Data Availability

All data produced in the present work are contained in the manuscript

## Notes

### Competing Interest Statement

The authors have declared no competing interest.

### Author Declarations

This retrospective cohort study employed a quantitative, non-experimental approach to classify and statistically analyze past events from January 2012 to December 2024. The Research Ethics Committee of Hospital Israelita Albert Einstein, in accordance with CNS Resolution No. 466 of 2012 and CNS Operational Standard No. 001 of 2013, granted approval for the proposed research project (CAAE number 65125022.6.0000.0071). The procedural form did not contain direct patient-identifying information.

